# Long-term clinical and patient-reported outcomes after multicomponent interventions for type 2 diabetes: follow-up of the INDICA multiarm cluster randomized controlled trial

**DOI:** 10.64898/2026.12.18.26370841

**Authors:** Yolanda Ramallo-Fariña, Miguel Angel Garcia-Bello, Rebeca Martinez-Lazaro, Anna M Wägner, Mauro Boronat Cortes, Isabel del Cura Gonzalez, Pedro Serrano-Aguilar, INDICA Team

## Abstract

**Objective:** Assess the long-term effects of the INDICA interventions on clinical variables, patient-reported outcomes (PROMs), diabetes-related complications, hospitalization and mortality.

**Design:** Post-trial follow-up of an open, community-based, multi-arm cluster randomized controlled trial

**Participants and setting:** 2,334 adults (18–65 years) with type 2 diabetes across 32 Primary Care Health Practices (PCHPs) in the Canary Islands, Spain.

**Interventions:** PCHPs were randomized to a Patient Intervention (PTI) aimed at improving patients’ self-management through educational and decision-support tools, a Professional Intervention (PFI) providing healthcare professionals with training and clinical decision-support resources, a Combined Intervention (CBI) incorporating both components, or Usual Care (UC). Active interventions were maintained for 24 months.

**Primary and secondary outcome measures:** HbA1c was the primary clinical outcome. Secondary outcomes included the Diabetes Complications Severity Index (DCSI) progression, a composite of DCSI progression, self-reported hospitalization, mortality, PROMs, biometrics and laboratory measurements.

**Randomization and Blinding:** Block permutation was used to assign PCHPs to the study arms. The primary recruitment unit was the Family Care Unit (FCU), consisting of a family physician and a nurse operating at the PCHP level. Within each allocated PCHP, six FCUs and 15 patients per FCU were randomly selected. Long-term outcome assessment for PROMs and hospitalizations was blinded to the study arm.

**Results:** *Numbers analysed:* Long-term HbA1c data were available for 91% of the original cohort (n= 2,125) and PROMs and hospitalizations for 69.8% (n=1,628). Complications data were analysed for 83.6% (n=1,951).

*Findings:* No intervention arm showed a statistically significant difference in HbA1c relative to UC (all p>.05) at 60 months. In comparison with UC, dietary adherence improved across all intervention groups, self-perceived health improved in the PFI and CBI groups, and diabetes-related knowledge remained higher in the PTI group. In participants with poor baseline glycemic control, the CBI significantly reduced DCSI progression compared with UC (adjusted rate ratio 0.55, 95% CI 0.34-0.89) and lowered the likelihood of self-reported hospitalization (adjusted OR 0.43, 95% CI 0.26-0.70). PTI was also associated with fewer self-reported hospitalizations in this subgroup (adjusted OR 0.62, 95% CI 0.38-0.998).

**Conclusions:** Although no long-term differences in HbA1c were observed, multicomponent interventions yielded sustained benefits in health behaviors, perceived health, and diabetes-related knowledge. Among participants with poorer baseline glycemic control (HbA1c >7%), combined patient-professional interventions were associated with fewer complications and hospitalizations. These findings underscore the importance of long-term follow-up in evaluating the real-world impact of complex interventions for chronic disease management.

**Trial registration:** ClinicalTrials.gov, NCT01657227 https://clinicaltrials.gov/study/NCT01657227

**INDICA TEAM:** The INDICA team included the following members: Andrés Sifre Perello (Molina Orosa Hospital), Ángela Trinidad Gutiérrez Pérez (Primary Care of Gran Canaria), Antonio Cabrera de León (Ntra Sra de la Candelaria University Hospital), Antonio García Quintana (Dr. Negrín University Hospital), Armando Carrillo Domínguez (Insular University Hospital), Bernardo Eusebio Herrera Domínguez (General de La Palma Hospital), Carlos Sedeño Pérez (Primary Care of Tenerife), Carlos Ramírez Álamo (Primary Care of Gran Canaria), Carmen Daranas Aguilar (Canary Islands Health Research Institute Foundation, FIISC), Carolina Guerra Marrero (Canary Islands Health Research Institute Foundation, FIISC), Cecilia Lobos Soto (Insular University Hospital), Dácil Alvarado Martel (Insular University Hospital), Daniel Hernández Obregón (Dr. Negrín University Hospital), Dulce N. Hernández Correa (Primary Care of Gran Canaria), Elsa Espinosa Pozuelo (Diabetes Patient’ association of Tenerife), Elsa Florido Mayor (Canary Islands Health Research Institute Foundation, FIISC), Engracia Pinilla Domínguez (Ntra Sra de la Candelaria University Hospital), Fátima Herrera García (University Hospital of Canary Island), Félix Bonilla Aguiar (Dr. José Molina Hospital), Francisco Cabrera López (Insular University Hospital), Gloria Guerra de la Torre (Primary Care of Gran Canaria), Gregorio Muelas Martín (Dr. Negrín University Hospital), Guillermo Monzón Monzón (Primary Care of Gran Canaria), Ignacio García Puente (Dr. Negrín University Hospital), Ignacio Llorente Gómez de Segura (Ntra Sra de la Candelaria University Hospital), Isabel García Calcerrada (Ntra Sra de la Candelaria University Hospital), Jacqueline Álvarez Pérez (Canary Islands Health Research Institute Foundation, FIISC), Jorge Federico Aldunate Page (Insular University Hospital), Jose Antonio García Dopico (University Hospital of Canary Island), Juan Andrés Báez Hernández (Primary Care of La Palma), Juan José Pérez Valencia (Primary Care of Tenerife), Leticia Rodríguez Rodríguez (Canary Islands Health Research Institute Foundation, FIISC), Lidia García Pérez (Canary Islands Health Research Institute Foundation, FIISC), Leopoldo Martín Martín (Hospital General de La Palma), Marcos Estupiñán Ramírez (Canary Islands Health Service, SCS), María Inmaculada González Pérez (Ntra Sra de la Candelaria University Hospital), María Isabel Visuerte Morales (University Hospital of Canary Island), María Pino Afonso Medina (Dr. Negrín University Hospital), Margarita Roldán Ruano (Primary Care of Gran Canaria), Marta Riaño Ruiz (Insular University Hospital), Marta Tejera Santana (Dr. Negrín University Hospital), Mercedes Lorenzo Medina (Dr. Negrín University Hospital), Miguel Juan Mora García (Primary Care of Gran Canaria), Nayra Pérez Delgado (Ntra Sra de la Candelaria University Hospital), Pablo Pedrianez Martín (Dr. Negrín University Hospital), Pedro de Pablos-Velasco (Dr. Negrín University Hospital), Pilar Peláez Alba (La Laguna University), Rafael Valcárcel (Primary Care of Tenerife), Remedios Castro Sánchez (Primary Care of Gran Canaria), Rodrigo Abreu González (Ntra Sra de la Candelaria University Hospital), Rosa Borges Trujillo (Dr. Negrín University Hospital), Sybille Kaiser Giradot (Primary Care of Tenerife) and Víctor Lorenzo Sellarés (University Hospital of Canary Island).

**Article summary:** *Strengths and limitations of this study:*

- INDICA is one of few studies to evaluate a multicomponent diabetes intervention over the long term, addressing a well-documented gap in the literature, where most trials of similar interventions report outcomes at 12 or 24 months or less and rarely assess long-term clinical outcomes such as complications, hospitalization, or mortality.
- The use of a validated ICD-coded severity index (DCSI) linked to real-world electronic health record data allowed complications to be quantified systematically across a large, pragmatic, cluster-randomized cohort, rather than relying solely on intermediate biomarkers such as HbA1c.
- The multi-arm design comparing patient-directed, professional-directed, and combined interventions allowed comparison of their long-term clinical outcomes and provided a basis for generating hypotheses about which intervention strategies may be associated with greater long-term benefit.
- Complications data were derived from structured coding in electronic health records rather than protocol-driven clinical assessment and were subject to a cluster-level exclusion for insufficient baseline ascertainment (5 of 32 practices), which may still leave residual under-recording in the retained sample; hospitalization was self-reported and available for only 69.8% of the cohort, introducing potential for missing-data bias.
- A system- or practice-level legacy effect is offered as a plausible, hypothesis-generating interpretation of the pattern of results, but was not directly tested with process-of-care.

## Introduction

Type 2 diabetes mellitus (T2DM) is a chronic condition in which long-term health outcomes depend heavily on sustained adherence to lifestyle recommendations and pharmacological treatment. Globally, the burden of T2DM is escalating: prevalence among adults over 65 is estimated at 23.7% [1], with incident cases in adults over 55 having surged by over 234% since 1990 [2]. The prevalence of diagnosed T2DM has been estimated at approximately 7% in regional Spanish healthcare databases, one of the highest rates in Europe [3–4], but the crisis is most acute in the Canary Islands, reaching the highest diabetes prevalence in Spain at 9.7% [5]. This high prevalence could be explained by sedentary lifestyles, low adherence to the Mediterranean diet among the local population and socioeconomic disadvantages [6]. Diabetes-related complications are also significantly more common [7]. Additionally, T2DM is increasingly associated with geriatric syndromes, which result in a significant deterioration in health related quality-of-life (HQoL), and impose an increasing financial burden on healthcare systems [8].

Despite the development of interventions aimed at improving patient health, many of which leverage the potential of information and communication technologies (ICTs) as supportive tools to promote lifestyle modifications and monitor health outcomes [9], most Randomized Controlled Trials (RCT) lack long-term follow-up. Consequently, they rely on short-term indicators, such as HbA1c, without evaluating the impact of these interventions on clinical outcomes, including complications or mortality [10]. Similarly, the long-term durability of Patient Reported Outcome Measures (PROM)-based benefits remains largely unexamined, despite multiple studies demonstrating the value of PROMs in capturing patients’ knowledge, behavior, and quality of life over the course of chronic disease management [11], and in supporting patient-centered care [12].

The INDICA study was a large, pragmatic, multi-arm cluster RCT conducted in primary care that evaluated two multicomponent interventions: one directed at patients and families (PTI), aimed at improving patients’ self-management through educational and decision-support tools; one directed at primary care professionals (PFI), providing healthcare professionals with training and clinical decision-support resources; and their combination (CBI), compared to usual care (UC). INDICA interventions produced temporary HbA1c reductions in the overall sample, with stronger longer-lasting effects observed among patients with baseline HbA1c >7% in a post hoc subgroup analysis, and improved PROMs at 24 months. The patient-targeted intervention (PTI) was the arm most likely to be cost-effective, especially in patients with baseline HbA1c > 7% [13–16].

The aim of this study was to evaluate the long-term effects of the INDICA interventions, examining whether previously observed effects on clinical and PROMs persisted, and whether the study arms differed in diabetes-related complications, hospitalization, as well as PROMs and mortality. We explored whether long-term clinical benefits might emerge even if intervention effects on HbA1c or health behaviors attenuated over time, as earlier improvements may have reduced cumulative exposure to risk factors and changes in clinical management may have persisted beyond the active intervention phase. Given the stronger 24-month effects previously observed among participants with poor baseline control (baseline HbA1c >7%) [13], we also examined whether long-term effects differed according to baseline glycemic control.

## Methods

### Design

The present study reports the long-term follow-up of an open, community-based, multi-arm cluster randomized controlled trial, INDICA. The INDICA study was originally conducted as a multicenter, four-arm cluster-randomized, pragmatic controlled trial in primary care settings in the Canary Islands, Spain. The study included 32 clusters corresponding to Primary Care Health Practices (PCHPs). PCHPs were randomly allocated to one of three multi-component behavioral intervention arms or UC. The interventions were tailored to distinct target groups: patients and their families (PTI), primary care professionals (PFI), or a combined intervention addressing both (CBI).

Following the 24-month active intervention period, all intervention activities were discontinued, and participants of the INDICA cohort continued to receive routine care. The detailed methodology and theoretical framework were documented in the previously published protocol [16] and the results of the initial 2-year follow-up have also been reported [13–16].

### Participants and Setting

The original INDICA cohort comprised 2,334 adults aged 18–65 years with T2DM diagnosed at least one year before enrolment, who used a mobile phone regularly, and were free from severe pre-specified diabetic-related complications at baseline. The primary recruitment unit was the Family Care Unit (FCU), consisting of a family physician and a nurse operating at the PCHP level.

The full cohort was considered for laboratory and biometric outcomes. However, the assessment of self-reported measures (PROMs, and self-reported hospitalization outcomes) was restricted to those who explicitly consented to follow-up contact. For the analysis of diabetes-related complications (DCSI), five PCHPs were excluded because the systematic absence of structured diagnostic coding prevented reliable longitudinal ascertainment. Consequently, the analytic sample for long-term complications included 1,951 participants across 27 PCHPs. Hospitalization and other patient reported data were available for 1,628 participants. Given that data availability varied across outcome measures, specific analytic samples were defined for each outcome (SI Table SI).

### Randomization and Allocation

The original trial used a multistage sampling and cluster-randomization procedure. First, the islands were stratified by geography. Second, PCHPs, which served as the unit of randomization, were randomly assigned to study arms using block permutation to ensure an equal distribution of interventions across each island. Within each PCHPs, six FCUs were randomly selected, and approximately 15 patients were randomly sampled per FCU. Randomization was executed via computer-generated random number sequences. Cluster allocation at the PCHP level was chosen specifically to prevent contamination bias among healthcare providers and patients.

### Interventions arms of the original INDICA trial

The PTI was based on knowledge transfer and behavior-change approaches grounded in patient-centred care frameworks [17, 18]. Participants and their relatives attended educational sessions and were encouraged to track their daily diet, physical activity, and selected clinical indicators. Self-monitoring information was used to generate semi-automated SMS feedback offering continuous behavioral support.

The PFI integrated clinical education with systemic support grounded in the behavior change theory [19]. Participating physicians and nurses attended educational workshops and were provided with an automated decision-support tool integrated directly into the electronic clinical records (ECR). Clinical data was used to generate monthly computerized feedback reports offering peer-benchmarked quality-of-care indicators.

The CBI involved the simultaneous intervention of both the patient and professional programs. Participants allocated to UC received the standard services routinely provided by the Canary Islands Health Service.

Following the delivery of the active interventions during the first 24 months, all intervention activities were formally discontinued. Between months 24 and 60, all cohort participants were managed strictly under routine real-world clinical practice conditions. Further details of the design have been published previously [16].

### Follow-up procedures and data sources

Recruitment and the active intervention period took place between February 2013 and October 2016. The extended long-term assessment was conducted between January 2019 and September 2020.

Baseline clinical and PROMs data were obtained as described in [13–15]. For the long term follow-up, laboratory, biometric, and complications data were obtained from ECR. PROMs and hospitalization data were collected through structured telephone interviews conducted by trained research personnel who were blinded to study arm. For laboratory and biometric outcomes, the ECR measurement closest to each participant’s 60-month post-recruitment date was selected. The mean follow-up time for HbA1c was 4.9 years (SD 0.5), for PROMs and hospitalizations was 6.2 years (SD 0.5). Interview timing differed by arm (5.8–6.6 years; SI Table SII).

For the ascertainment of diabetes-related complications, all relevant diagnostic information recorded from trial enrollment through 60 months was retrieved from both primary care, specialist and hospital ECR.

### Clinical outcomes

The primary clinical outcome was HbA1c (%), with baseline HbA1c included as a covariate in the analysis. Secondary outcomes comprise a set of biometric and laboratory measurements: Body Mass Index (BMI, kg/m^2^), systolic blood pressure (SBP, mmHg) and diastolic blood-pressure (DBP, mmHg), total cholesterol (mg/dL) and lipid fractions (LDL (mg/dL), HDL (mg/dL).

### Patient-reported outcomes and health behaviours

Diabetes knowledge was evaluated using the 30-item Diabetes Knowledge Test (DIATEK), a questionnaire specifically developed for the INDICA study, with total scores ranging from 0 to 30 [16].

Diabetes-related empowerment was assessed using the Diabetes Empowerment Scale-Short Form (DES-SF) [20]. It is a validated questionnaire resulting in a total score ranging from 8 to 40, a higher score indicates higher levels of patient empowerment.

Adherence to the Mediterranean diet was assessed using the 14-item Mediterranean Diet Adherence Screener (MEDAS) [21]. The total score ranges from 0 to 14, and is usually interpreted as low (0–6), moderate (7–10), or high (11–14) adherence.

Disease-specific health-related quality of life was measured using the 19-item Audit of Diabetes-Dependent Quality of Life (ADDQoL-19) [22]. Weighted scores range from -9 to +3, with more negative values indicating a greater adverse impact of diabetes on quality of life.

Generic health-related quality of life was assessed using the EQ-5D-5L index where 1 represents full health, a score of 0 is equivalent to death and negative scores represent health states perceived as worse than death by population. Self-perceived general health was further quantified using its Visual Analog Scale (VAS) ranging from 0 (worst imaginable health) to 100 (best imaginable health) [23].

Diabetes-specific emotional distress was evaluated using the two-item Diabetes Distress Scale (DDS2) [24]. This brief screening tool assesses two core domains: feeling overwhelmed by diabetes self-management demands and feeling frequently unsuccessful in adhering to the diabetes regimen. Both items are scored on a 6-point response scale. Total mean scores are usually interpreted as low (< 2), moderate (2.0-2.9) , or high (≥ 3), with the latter indicating clinically meaningful distress.

Other variables collected during the interview were smoking status, current diabetes treatments, and any hospital admissions within the long-term follow-up.

### Complications

Long-term clinical complications were systematically evaluated using RWD extracted from the ECR, utilizing ICD-9 (primary care) and ICD-10 (hospital discharge/CMBD) codes to calculate the validated Diabetes Complications Severity Index (DCSI) [25, 26]. The DCSI aggregates severity across seven clinical domains, including *retinopathy*, *nephropathy*, *neuropathy, peripheral vascular disease, cerebrovascular disease, metabolic complications* and *cardiovascular disease*. The resulting score ranges from 0 to 13, where higher values indicate more severe complications. A DCSI score above 3 has been identified as a critical threshold associated with an increased risk of mortality. More details are provided in SI Table SIII.

### Data analysis

To account for the cluster-randomised design, we fitted multilevel mixed-effects models with PCHPs as the clustering unit. Models were adjusted for baseline values of dependent variables, time elapsed since diagnosis and time since recruitment. The intervention effect was considered a fixed effect, while the intercept was treated as a random effect across PCHPs in these models. For each outcome, intervention effects were estimated at each follow-up time point as adjusted mean differences between each intervention arm and UC. For dichotomous dependent variables, multivariate logistic regression was performed using the same fixed and random effect structure.

DCSI progression was evaluated using three complementary outcomes: (1) the increase in DCSI score from baseline to long-term follow-up, analysed as a count-like outcome using a mixed-effects negative binomial model with follow-up time included as an offset; (2) a binary indicator of any DCSI increase (≥1 point), analysed using mixed-effects logistic regression; and (3) a composite outcome of DCSI increase ≥1 point or all-cause death, also analysed using mixed-effects logistic regression. Although the DCSI is a bounded, severity-weighted index rather than a conventional event count, its cumulative increase takes non-negative integer values and exhibits a markedly right-skewed distribution. A negative binomial model was selected to accommodate overdispersion relative to a Poisson model. Exponentiated coefficients from the negative binomial model were interpreted as ratios of expected DCSI progression rates (i.e., DCSI point increases per unit of follow-up time). Self-reported hospitalization was analysed as a binary outcome using mixed-effects logistic regression. DCSI and hospitalization models included study arm as a fixed effect and were adjusted for age at diabetes diagnosis, sex, time since diabetes diagnosis at recruitment, baseline DCSI score, and baseline HbA1c. All models included a random intercept for PCHP to account for clustering. Given that the original 24-month analyses suggested greater intervention effects among participants with poorer baseline glycemic control [14], effect modification by baseline HbA1c was assessed for the main long-term complication and hospitalization outcomes. Baseline HbA1c was categorized as ≤7% or >7%, and study group × baseline HbA1c category interaction terms were included in the corresponding models. In view of the evidence of heterogeneity by baseline glycemic control, estimates were also obtained separately for participants with baseline HbA1c >7%, in addition to analyses of the full sample. Five-year survival was compared across study arms using the log-rank test.

Missing data for surviving patients were addressed using Multiple Imputation by Chained Equations (MICE) with 100 imputations, assuming a missing-at-random mechanism. Imputations were performed separately by intervention arm to account for potential interactions. No imputation was performed for DCSI outcomes because the absence of a recorded complication in the ECR could not be distinguished from under-recording of an existing complication, precluding reliable identification of missing data. All analyses were performed using R 4.3 [27] and STATA V.15 [28].

### Patient and Public Involvement

Patients were actively involved in the design of the INDICA trial. Two associations of people with T2DM in the Canary Islands were included from the beginning of the study as part of the research team, with an active participation in the design of the interventions and selection of the outcomes measured. In the same way, primary care professionals and clinical management staff participated in preparation of the protocol. The patients and professionals included in the study could express their satisfaction with the interventions through a questionnaire, as well as through focus groups and in-depth interviews that will be the subject of another study. Finally, we established a commitment with patients and healthcare professionals to share the results with them in an easy-to-understand way.

## Results

At baseline, the whole sample comprised 2,334 participants and the average age was 55.7 ± 7.1 years, in which females represented just over half of the population (51.9%). Participant flow, cluster allocation across the four study arms, and long-term data availability by source are summarized in Figure 1. At the time of recruitment, 47.6% of the patients had an HbA1c > 7%. The baseline characteristics of the whole sample are shown in Table 1.

**Figure 1.**
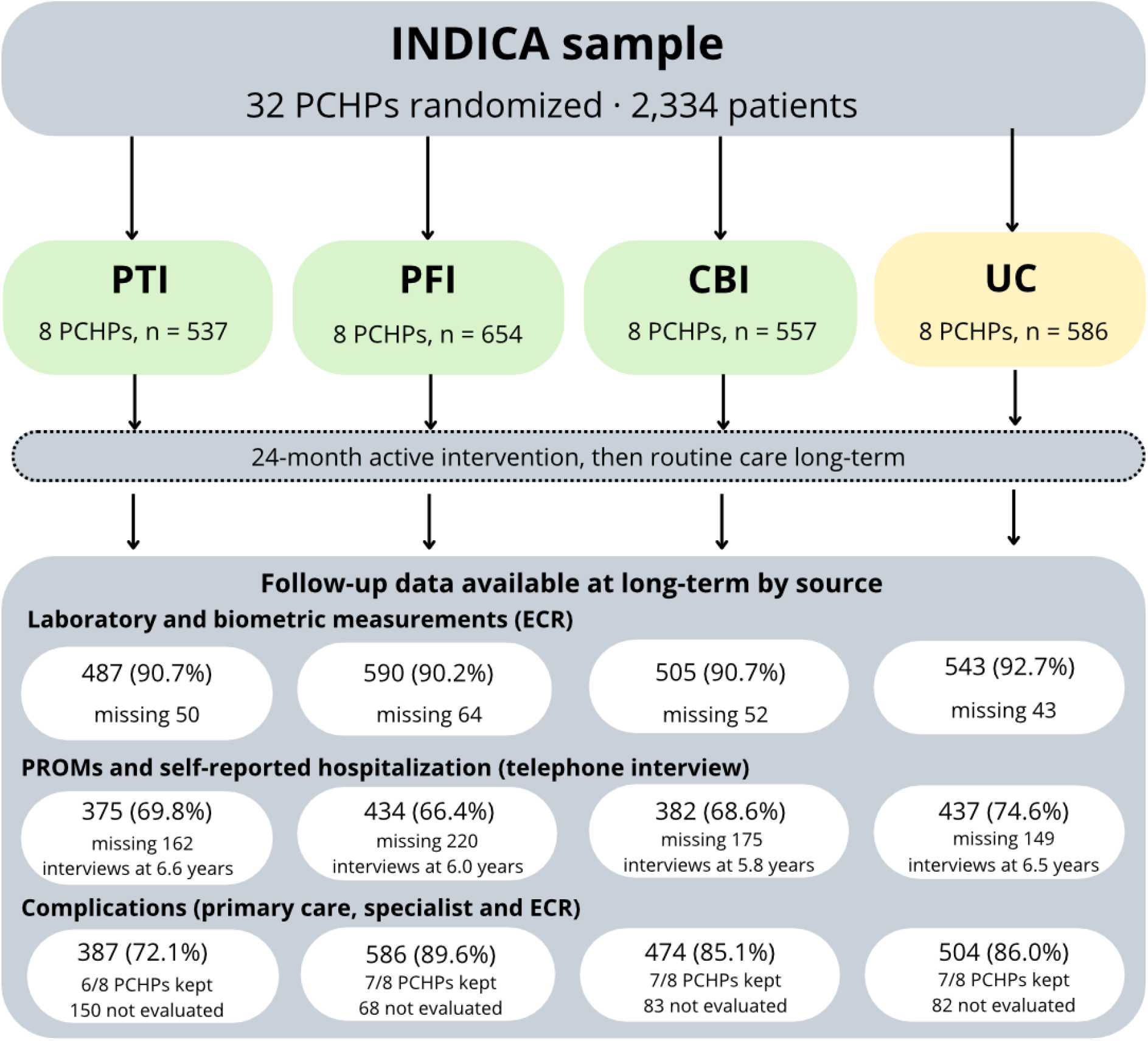
Flow diagram of participants in the INDICA long-term follow-up Abbreviations: CBI, combined intervention; PCHP, primary care health practice; PFI, professional-targeted intervention; PROMs, patient-reported outcome measures; PTI, patient-targeted intervention; UC, usual care. DCSI, Diabetes Complications Severity Index.

**Table 1.** Baseline characteristics of participants by study arm.

| **Characteristic** | **PTI (n=537)** | **PFI (n=654)** | **CBI (n=557)** | **UC (n=586)** |
|---|---|---|---|---|
| Total sample (n= 2,334) |  |  |  |  |
| Whole sample, n (% of cohort) | 537 (23.0) | 654 (28.0) | 557 (23.9) | 586 (25.1) |
| Baseline HbA1c >7%, n (%) | 261 (48.6) | 282 (43.1) | 299 (53.7) | 269 (45.9) |
| PCHPs, n | 8 | 8 | 8 | 8 |
| **Sociodemographic variables** |  |  |  |  |
| Age at recruitment, years, mean (SD) | 55.9 (7.0) | 56.2 (7.0) | 55.5 (7.1) | 55.2 (7.3) |
| Male sex, n (%) | 284 (52.9) | 288 (44.0) | 264 (47.4) | 286 (48.8) |
| Level of education |  |  |  |  |
| Low, n (%) | 323 (60.2) | 409 (62.5) | 347 (62.3) | 379 (64.7) |
| Medium, n (%) | 159 (29.6) | 176 (26.9) | 147 (26.4) | 157 (26.8) |
| High, n (%) | 55 (9.9) | 69 (10.6) | 63 (11.2) | 50 (8.5) |
| **Clinical variables** |  |  |  |  |
| Time since diagnosis, years, mean (SD) | 8.4 (6.8) | 8.2 (6.1) | 8.9 (6.3) | 8.6 (6.8) |
| Insulin use, n (%) | 88 (16.4) | 117 (17.9) | 106 (19.1) | 117 (20.0) |
| **Complications (DCSI)** |  |  |  |  |
| PCHPs included in the DCSI analysis, n | 6 | 7 | 7 | 7 |
| Patients evaluated for complications, (n=1,951), n (%) | 387 (72.1) | 586 (89.6) | 474 (85.1) | 504 (86.0) |
| DCSI at baseline, mean (SD) | 0.28 (0.66) | 0.20 (0.54) | 0.18 (0.51) | 0.25 (0.61) |
| DCSI >0 at baseline, n (%) | 73 (18.9) | 87 (14.8) | 66 (13.9) | 91 (18.1) |
| Patients evaluated for hospitalization, (n=1,628), n (%) | 375 (69.8) | 434 (66.4) | 382 (68.6) | 437 (74.6) |
| **Laboratory and biometric measurements** |  |  |  |  |
| HbA1c, %, mean (SD) | 7.3 (1.5) | 7.2 (1.4) | 7.4 (1.5) | 7.3 (1.5) |
| BMI, kg/m<sup>2</sup>, mean (SD) | 31.6 (5.7) | 32.4 (6.0) | 32.1 (5.8) | 32.1 (6.0) |
| SBP, mm Hg, mean (SD) | 133 (18) | 133 (18) | 132 (17) | 133 (18) |
| DBP, mm Hg, mean (SD) | 84 (10) | 85 (10) | 85 (10) | 84 (10) |
| Total cholesterol, mg/dL, mean (SD) | 190 (39) | 189 (39) | 189 (40) | 187 (40) |
| LDL cholesterol, mg/dL, mean (SD) | 108 (33) | 108 (33) | 107 (35) | 108 (36) |
| HDL cholesterol, mg/dL, mean (SD) | 49.1 (12.0) | 48.6 (12.3) | 49.3 (13.0) | 47.7 (12.6) |
| **Patient-reported outcome measures** |  |  |  |  |
| Knowledge (DIATEK), mean (SD) | 19.1 (5.2) | 19.4 (5.6) | 19.6 (5.4) | 18.8 (5.5) |
| Empowerment (DES-SF), mean (SD) | 26.5 (9.1) | 27.2 (8.9) | 28.0 (8.3) | 26.2 (9.3) |
| Adherence to Mediterranean diet (MEDAS), mean (SD) | 8.0 (2.6) | 8.1 (2.6) | 8.3 (2.5) | 8.0 (2.6) |
| Diabetes distress (DDS2), mean (SD) | 2.7 (1.2) | 2.5 (1.2) | 2.7 (1.2) | 2.6 (1.1) |
| Diabetes-dependent quality of life (ADDQoL), mean (SD) | −1.7 (1.9) | −1.8 (1.9) | −1.7 (1.8) | −2.0 (2.0) |
| Health-related quality of life (EQ-5D-5L index), mean (SD) | 0.865 (0.185) | 0.878 (0.157) | 0.856 (0.192) | 0.851 (0.194) |
| Self-perceived health (EQ-5D VAS), mean (SD) | 71.5 (18.3) | 69.3 (16.9) | 68.8 (17.3) | 69.6 (18.9) |

Values are n (%) or mean (SD). Percentages are of the arm total, except participants per arm (% of the whole cohort, n=2,334).
Abbreviations: ADDQoL, Audit of Diabetes-Dependent Quality of Life; BMI, body mass index; CBI, combined intervention; DBP, diastolic blood pressure; DCSI, Diabetes Complications Severity Index; DDS2, Diabetes Distress Scale (2-item); DES-SF, Diabetes Empowerment Scale-Short Form; DIATEK, Diabetes Knowledge Test; EQ-5D-5L, EuroQol 5-dimension 5-level questionnaire; HbA1c, glycated haemoglobin; HDL, high-density lipoprotein; LDL, low-density lipoprotein; MEDAS, Mediterranean Diet Adherence Screener; PCHP, primary care health practice; PFI, professional-targeted intervention; PTI, patient-targeted intervention; SBP, systolic blood pressure; UC, usual care; VAS, visual analogue scale.

### Laboratory and Biometric Measurements

Regarding glycemic control, no intervention group showed statistically significant differences in mean HbA1c relative to UC at the long-term follow-up, either in the overall sample or among participants with poorer baseline glycemic control (HbA1c > 7%) (Table 2). As previously reported, HbA1c differences between intervention arms and usual care during the 24-month active phase were transient, with the PTI reduction weakening over the first 12 months, and were more pronounced among participants with baseline HbA1c > 7% [13] (SI Table SIV).

**Table 2.** Adjusted mean differences (95% CI) versus usual care in laboratory and biometric measurements at long-term follow-up.

|  | **PTI vs UC** |  | **PFI vs UC** |  | **CBI vs UC** |  |
| **Outcome** | **Adjusted mean difference (95% CI)** | ***p* value** | **Adjusted mean difference (95% CI)** | ***p* value** | **Adjusted mean difference (95% CI)** | ***p* value** |
|---|---|---|---|---|---|---|
| **Whole sample** |  |  |  |  |  |  |
| HbA1c, % | −0.11 (−0.28 to 0.06) | 0.219 | −0.09 (−0.25 to 0.08) | 0.295 | −0.06 (−0.23 to 0.11) | 0.483 |
| BMI, kg/m<sup>2</sup> | 0.32 (−0.12 to 0.76) | 0.155 | 0.13 (−0.29 to 0.54) | 0.547 | 0.10 (−0.29 to 0.49) | 0.608 |
| SBP, mm Hg | −0.9 (−3.3 to 1.5) | 0.457 | −1.6 (−3.9 to 0.7) | 0.167 | 0.1 (−2.3 to 2.5) | 0.941 |
| DBP, mm Hg | 0.0 (−1.7 to 1.7) | 0.980 | −0.8 (−2.4 to 0.9) | 0.358 | −0.4 (−2.1 to 1.3) | 0.646 |
| Total cholesterol, mg/dL | 1.6 (−3.1 to 6.2) | 0.506 | −1.8 (−6.3 to 2.6) | 0.425 | −1.1 (−5.7 to 3.5) | 0.644 |
| LDL cholesterol, mg/dL | −0.2 (−4.0 to 3.9) | 0.993 | −0.7 (−4.6 to 3.1) | 0.702 | −1.0 (−5.0 to 2.9) | 0.611 |
| HDL cholesterol, mg/dL | 1.8 (0.2 to 3.3) | 0.030 | 1.2 (−0.4 to 2.7) | 0.137 | 0.1 (−1.4 to 1.7) | 0.863 |
| **Baseline HbA1c >7%** |  |  |  |  |  |  |
| HbA1c, % | −0.08 (−0.34 to 0.18) | 0.546 | −0.20 (−0.47 to 0.04) | 0.100 | −0.10 (−0.35 to 0.16) | 0.451 |
| BMI, kg/m<sup>2</sup> | 0.33 (−0.28 to 0.94) | 0.287 | −0.16 (−0.71 to 0.39) | 0.564 | 0.10 (−0.37 to 0.57) | 0.683 |
| SBP, mm Hg | 1.0 (−2.2 to 4.2) | 0.547 | −1.3 (−4.4 to 1.9) | 0.433 | 0.3 (−2.8 to 3.4) | 0.858 |
| DBP, mm Hg | 0.3 (−1.9 to 2.4) | 0.809 | −0.4 (−2.5 to 1.7) | 0.683 | −0.1 (−2.0 to 2.2) | 0.912 |
| Total cholesterol, mg/dL | 5.5 (−1.1 to 12.1) | 0.103 | 4.4 (−2.0 to 10.9) | 0.175 | 3.7 (−2.6 to 10.0) | 0.249 |
| LDL cholesterol, mg/dL | 1.1 (−4.3 to 6.5) | 0.699 | 3.4 (−1.8 to 8.7) | 0.200 | 1.9 (−3.2 to 7.1) | 0.463 |
| HDL cholesterol, mg/dL | 1.7 (−0.1 to 3.4) | 0.067 | 1.0 (−0.8 to 2.7) | 0.281 | 0.4 (−1.3 to 2.1) | 0.646 |

Adjusted mean differences versus usual care, estimated with mixed-effects models and adjusted for years since diabetes diagnosis, sex and the baseline value of each variable.
Abbreviations: BMI, body mass index; CBI, combined intervention; DBP, diastolic blood pressure; HbA1c, glycated haemoglobin; HDL, high-density lipoprotein; LDL, low-density lipoprotein; PFI, professional-targeted intervention; PTI, patient-targeted intervention; SBP, systolic blood pressure; UC, usual care.

Regarding secondary clinical outcomes, such as changes in BMI, SBP, DBP, total cholesterol, and LDL cholesterol, intervention effects were subtle or not sustained at the long-term follow-up. The only sustained biometric exception was a statistically significant improvement in HDL exclusively within the PTI group [adjusted mean difference (AMD) 1.8 mg/dL, 95% CI 0.2-3.3; p=.030; Table 2].

### Patient-Reported Outcome Measures (PROMs)

As shown in Table 3, MEDAS scores were significantly higher than in the UC group in all three intervention arms (PTI: AMD 0.7, 95% CI 0.3 to 1.1; p = .002; PFI: 0.5, 95% CI 0.03 to 0.9, p = .036; CBI: 0.6, 95% CI 0.2 to 1.0; p = .008). Diabetes knowledge was significantly higher in the PTI group (AMD 1.4, 95% CI 0.8 to 2.1; p < .001), whereas differences for PFI (0.6, 95% CI −0.04 to 1.2, p = .064) and CBI (0.5, 95% CI −0.1 to 1.2, p = .088) were not statistically significant. In contrast, the PFI and CBI groups reported significantly better perceived health status than UC (PFI: AMD 4.6 points, 95% CI 1.6 to 7.6, p = .002; CBI: 3.4 points, 95% CI 0.4 to 6.4; p = .028), whereas the difference in PTI was not statistically significant (2.6 points, 95% CI −0.5 to 5.6; p = .098). However, the early improvements in other psychosocial and behavioural domains, such as empowerment, diabetes-related quality of life , generic quality of life, diabetes distress and smoking cessation, were not sustained at long-term follow-up (all p ≥ .140; Table 3). During the 24-month active intervention phase, previously reported effects included transient improvements in smoking cessation, empowerment, quality of life related with diabetes and diabetes related distress, with some variation across intervention arms [13] (see SI Table SV).

**Table 3.** Patient-reported outcomes at long-term follow-up: adjusted differences (95% CI) versus usual care.

|  | **PTI vs UC** |  | **PFI vs UC** |  | **CBI vs UC** |  |
| **Outcome** | **Adjusted difference (95% CI)** | ***p* value** | **Adjusted difference (95% CI)** | ***p* value** | **Adjusted difference (95% CI)** | ***p* value** |
|---|---|---|---|---|---|---|
| Knowledge (DIATEK) | 1.4 (0.8 to 2.1) | **<0.001** | 0.6 (−0.04 to 1.2) | 0.064 | 0.5 (−0.1 to 1.2) | 0.088 |
| Empowerment (DES-SF) | 0.8 (−0.7 to 2.1) | 0.300 | 0.5 (−1.0 to 2.1) | 0.519 | 0.3 (−1.3 to 1.8) | 0.757 |
| Adherence to Mediterranean diet (MEDAS) | 0.7 (0.3 to 1.1) | **0.002** | 0.5 (0.03 to 0.9) | **0.036** | 0.6 (0.2 to 1.0) | **0.008** |
| Smoking in baseline smokers, OR* | 0.45 (0.15 to 1.3) | 0.140 | 0.79 (0.28 to 2.2) | 0.652 | 0.89 (0.29 to 2.75) | 0.839 |
| Diabetes distress (DDS2) | −0.02 (−0.23 to 0.19) | 0.849 | −0.04 (−0.25 to 0.17) | 0.686 | −0.03 (−0.24 to 0.18) | 0.791 |
| Diabetes-dependent quality of life (ADDQoL) | 0.12 (−0.16 to 0.39) | 0.405 | −0.04 (−0.31 to 0.23) | 0.773 | −0.02 (−0.26 to 0.30) | 0.899 |
| Health-related quality of life (EQ-5D-5L index) | 0.01 (−0.04 to 0.07) | 0.661 | 0.00 (−0.05 to 0.05) | 0.953 | 0.01 (−0.04 to 0.07) | 0.627 |
| Self-perceived health (EQ-5D VAS) | 2.6 (−0.5 to 5.6) | 0.098 | 4.6 (1.6 to 7.6) | **0.002** | 3.4 (0.4 to 6.4) | **0.028** |

Values are adjusted mean differences (95% CI) versus usual care, derived from mixed-effects models adjusted for years since diabetes diagnosis, sex and the baseline value of the outcome.
\*Odds ratio (95% CI) from a mixed-effects logistic regression model fitted only in baseline smokers (PTI, n=114; PFI, n=156; CBI, n=109; UC, n=145) and adjusted for years since diagnosis and sex.
Abbreviations: ADDQoL, Audit of Diabetes-Dependent Quality of Life; CBI, combined intervention; DDS2, Diabetes Distress Scale (2-item); DES-SF, Diabetes Empowerment Scale-Short Form; DIATEK, Diabetes Knowledge Test; EQ-5D-5L, EuroQol 5-dimension 5-level questionnaire; MEDAS, Mediterranean Diet Adherence Screener; OR, odds ratio; PFI, professional-targeted intervention; PTI, patient-targeted intervention; UC, usual care; VAS, visual analogue scale.

### Complications, self-reported hospitalizations and survival

DCSI analyses included 1,951 participants from 27 PCHPs after exclusion of the five PCHPs with insufficient structured ascertainment of diabetes-related complications, as described in the Methods. At baseline, there were no significant differences across the intervention arms in the mean DCSI score (p=.188), the proportion of patients with existing complications (DCSI > 0; p=0.299) (Table 1).

Based on the 24-month findings [13], we tested for effect modification by baseline HbA1c (≤ 7% vs. > 7%). The group × HbA1c interaction was significant for DCSI increase (p=.016), DCSI increase ≥1 (p=.046), and the composite outcome (p=.044), and borderline for self-reported hospitalization (p=.051). Crude subgroup analyses confirmed that significant between-group differences were driven entirely by patients with HbA1c > 7%, yielding no significant differences in the overall unstratified sample or the baseline well-controlled subgroup (Table 4).

**Table 4.**
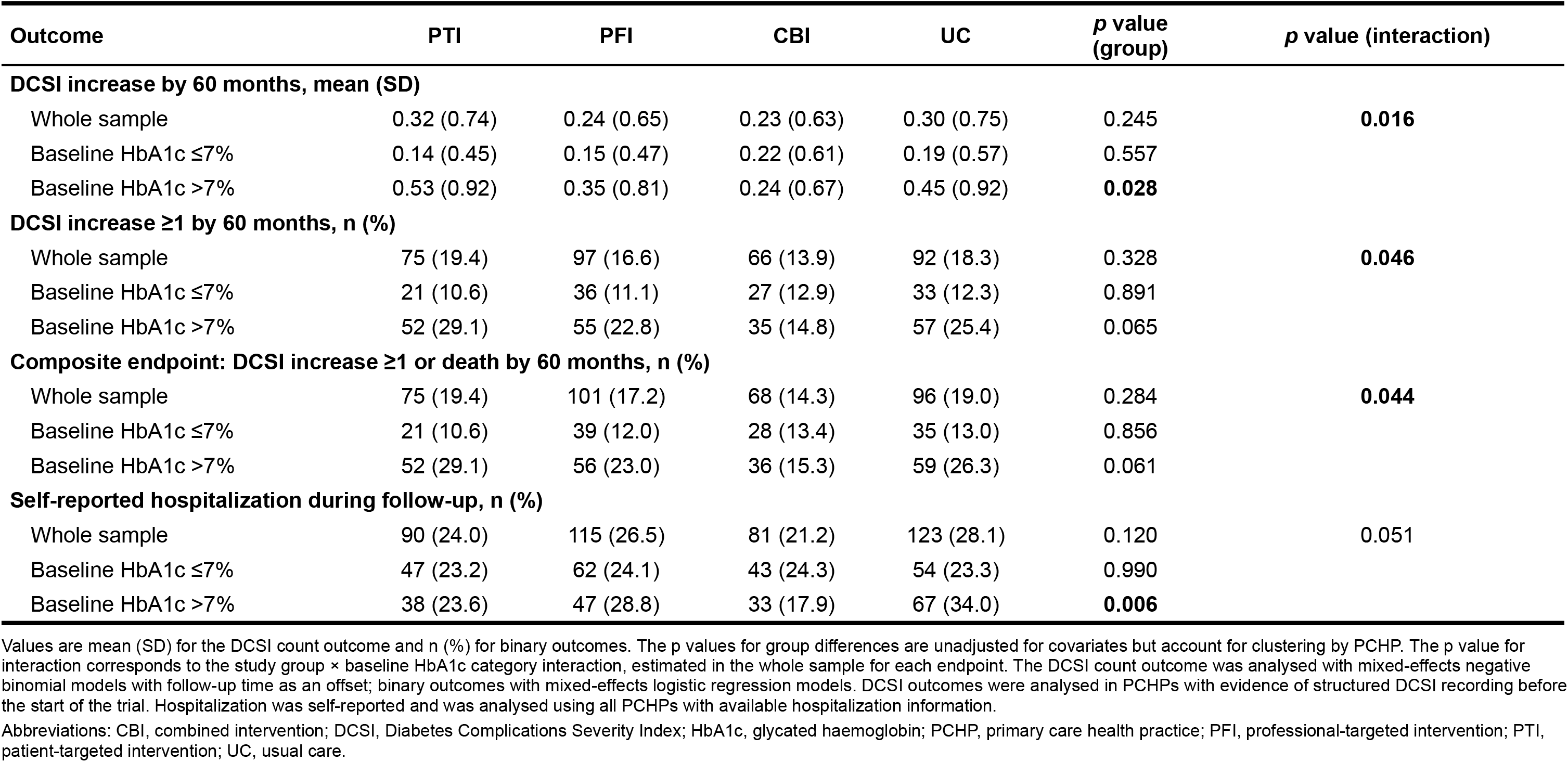
Crude outcomes at 60 months by baseline HbA1c category and study arm.

| **Outcome** | **PTI** | **PFI** | **CBI** | **UC** | ***p* value (group)** | ***p* value (interaction)** |
|---|---|---|---|---|---|---|
| **DCSI increase by 60 months, mean (SD)** |  |  |  |  |  |  |
| Whole sample | 0.32 (0.74) | 0.24 (0.65) | 0.23 (0.63) | 0.30 (0.75) | 0.245 | **0.016** |
| Baseline HbA1c ≤7% | 0.14 (0.45) | 0.15 (0.47) | 0.22 (0.61) | 0.19 (0.57) | 0.557 |  |
| Baseline HbA1c >7% | 0.53 (0.92) | 0.35 (0.81) | 0.24 (0.67) | 0.45 (0.92) | **0.028** |  |
| **DCSI increase ≥1 by 60 months, n (%)** |  |  |  |  |  |  |
| Whole sample | 75 (19.4) | 97 (16.6) | 66 (13.9) | 92 (18.3) | 0.328 | **0.046** |
| Baseline HbA1c ≤7% | 21 (10.6) | 36 (11.1) | 27 (12.9) | 33 (12.3) | 0.891 |  |
| Baseline HbA1c >7% | 52 (29.1) | 55 (22.8) | 35 (14.8) | 57 (25.4) | 0.065 |  |
| **Composite endpoint: DCSI increase ≥1 or death by 60 months, n (%)** |  |  |  |  |  |  |
| Whole sample | 75 (19.4) | 101 (17.2) | 68 (14.3) | 96 (19.0) | 0.284 | **0.044** |
| Baseline HbA1c ≤7% | 21 (10.6) | 39 (12.0) | 28 (13.4) | 35 (13.0) | 0.856 |  |
| Baseline HbA1c >7% | 52 (29.1) | 56 (23.0) | 36 (15.3) | 59 (26.3) | 0.061 |  |
| **Self-reported hospitalization during follow-up, n (%)** |  |  |  |  |  |  |
| Whole sample | 90 (24.0) | 115 (26.5) | 81 (21.2) | 123 (28.1) | 0.120 | 0.051 |
| Baseline HbA1c ≤7% | 47 (23.2) | 62 (24.1) | 43 (24.3) | 54 (23.3) | 0.990 |  |
| Baseline HbA1c >7% | 38 (23.6) | 47 (28.8) | 33 (17.9) | 67 (34.0) | **0.006** |  |

Values are mean (SD) for the DCSI count outcome and n (%) for binary outcomes. The p values for group differences are unadjusted for covariates but account for clustering by PCHP. The p value for interaction corresponds to the study group × baseline HbA1c category interaction, estimated in the whole sample for each endpoint. The DCSI count outcome was analysed with mixed-effects negative binomial models with follow-up time as an offset; binary outcomes with mixed-effects logistic regression models. DCSI outcomes were analysed in PCHPs with evidence of structured DCSI recording before the start of the trial. Hospitalization was self-reported and was analysed using all PCHPs with available hospitalization information.
Abbreviations: CBI, combined intervention; DCSI, Diabetes Complications Severity Index; HbA1c, glycated haemoglobin; PCHP, primary care health practice; PFI, professional-targeted intervention; PTI, patient-targeted intervention; UC, usual care.

In adjusted analyses of DCSI increase, no intervention arm differed significantly from UC in the full sample. Among participants with baseline HbA1c > 7%, however, the estimated rate of DCSI progression was 45% lower in the CBI group than in the UC (DCSI progression rate 0.55 95% CI 0.34–0.89; p=.016). Similarly, CBI was associated with lower odds of DCSI increase ≥1 in this subgroup (OR 0.54, 95% CI 0.29–0.98; p=.043) (Table 5).

**Table 5.** Adjusted effects versus usual care on diabetes complications, the composite endpoint and hospitalization at 60 months, in the whole sample and in participants with baseline HbA1c >7%.

|  | **PTI vs UC** |  | **PFI vs UC** |  | **CBI vs UC** |  |
| **Outcome** | **DCSI PRR or OR (95% CI)** | ***p* value** | **DCSI PRR or OR (95% CI)** | ***p* value** | **DCSI PRR or OR (95% CI)** | ***p* value** |
|---|---|---|---|---|---|---|
| **Whole sample** |  |  |  |  |  |  |
| DCSI score increase, DCSI PRR (95% CI) (n=1,875) | 0.97 (0.68 to 1.37) | 0.841 | 0.79 (0.57 to 1.10) | 0.166 | 0.76 (0.54 to 1.08) | 0.127 |
| DCSI increase ≥1, OR (n=1,875) | 1.04 (0.69 to 1.57) | 0.859 | 0.91 (0.62 to 1.33) | 0.622 | 0.69 (0.46 to 1.05) | 0.081 |
| DCSI increase ≥1 or death, OR (n=1,875) | 0.98 (0.66 to 1.44) | 0.900 | 0.90 (0.63 to 1.29) | 0.565 | 0.68 (0.46 to 0.997) | **0.048** |
| Self-reported hospitalization, OR (n=1,572) | 0.80 (0.58 to 1.11) | 0.183 | 0.92 (0.68 to 1.25) | 0.608 | 0.68 (0.49 to 0.95) | **0.024** |
| **Baseline HbA1c >7%** |  |  |  |  |  |  |
| DCSI score increase, RR (n=879) | 1.08 (0.68 to 1.74) | 0.738 | 0.76 (0.48 to 1.20) | 0.235 | 0.55 (0.34 to 0.89) | **0.016** |
| DCSI increase ≥1, OR (n=879) | 1.25 (0.69 to 2.27) | 0.466 | 0.94 (0.53 to 1.67) | 0.841 | 0.54 (0.29 to 0.98) | **0.043** |
| DCSI increase ≥1 or death, OR (n=879) | 1.18 (0.65 to 2.12) | 0.586 | 0.92 (0.52 to 1.61) | 0.766 | 0.52 (0.29 to 0.94) | **0.032** |
| Self-reported hospitalization, OR (n=705) | 0.62 (0.38 to 1.00) | **0.049** | 0.84 (0.53 to 1.32) | 0.441 | 0.43 (0.26 to 0.70) | **<0.001** |

All estimates are relative to the Usual Care (UC) group as the reference category. Estimates are derived from separate mixed-effects regression models, each including a random intercept for Primary Care Health Practices (PCHPs) to account for clustering, and adjusted for study group, age at diabetes onset, time since diabetes diagnosis, sex, baseline DCSI, and baseline HbA1c. DCSI increase (count) was modeled using negative binomial regression and is reported as an adjusted Rate Ratio (RR). DCSI increase ≥ 1, the composite endpoint of DCSI increase ≥ 1 or death, and self-reported hospitalization were modeled using logistic regression and are reported as adjusted Odds Ratios (OR). Analyses are complete-case with respect to the model covariates. Of the 1,951 patients evaluated for DCSI outcomes (27 PCHPs), 76 were excluded from the adjusted models because baseline HbA1c was missing, leaving n = 1,875. Of the 1,628 patients with self-reported hospitalization data, 56 were excluded for the same reason, leaving n = 1,572. Sample sizes for the subgroup with baseline HbA1c >7% were n = 879 (DCSI outcomes) and n = 705 (hospitalization).
Abbreviations: CBI, combined intervention; DCSI, Diabetes Complications Severity Index; HbA1c, glycated haemoglobin; DCSI PRR, DCSI progression rate ratio; OR, odds ratio; PFI, professional-targeted intervention; PTI, patient-targeted intervention; UC, usual care.

For the composite outcome of DCSI increase ≥1 or death, CBI was associated with significantly lower odds than usual care in the full sample (OR 0.68, 95% CI 0.46–0.997; p=.048) and among participants with baseline HbA1c > 7% (OR 0.52, 95% CI 0.29–0.94; p=.032) (Table 5).

For self-reported hospitalization, CBI was associated with lower odds than usual care in the full sample (OR 0.68, 95% CI 0.49–0.95; p=.024). In the HbA1c > 7% subgroup, lower odds were achieved by both the CBI arm (OR 0.43, 95% CI 0.26–0.70; p<.001) and the PTI arm (OR 0.62, 95% CI 0.38–1.00; p=.049) (Table 5).

No statistically significant differences in five years survival were observed between any intervention arm and UC (all p > .05). Overall mortality was low, with only 23 deaths (1.0%) during follow-up.

## Discussion

This long-term follow-up of INDICA found no sustained effect on HbA1c in any arm, although some patient-reported benefits persisted: adherence to the Mediterranean diet in all three intervention arms, diabetes-related knowledge in PTI, and self-perceived health in PFI and CBI. DCSI progression did not differ between arms in the whole sample. In an exploratory subgroup of participants with poorer baseline glycemic control (baseline HbA1c >7%), CBI was associated with lower DCSI progression, lower odds of the composite of DCSI progression or death, and fewer self-reported hospitalizations, and PTI with fewer hospitalizations. In the whole sample, CBI was also associated with lower odds of hospitalization and, borderline, of the composite outcome. Together, these findings suggest that the long-term value of complex multicomponent interventions may not be fully captured by short-term changes in HbA1c alone. At 24 months, INDICA had shown early HbA1c reductions, most consistently with PTI and more marked among participants with baseline HbA1c >7%, together with improvements in several PROMs and, in the arms involving professionals, in blood pressure [13,14]. The HbA1c effects were transient: they weakened after 12 months and had disappeared in all intervention arms by 24 months [13], and were still absent at long-term follow-up. Some PROMs followed a different pattern: dietary adherence remained significantly better than in UC in all three intervention arms, diabetes-related knowledge in PTI, and self-perceived health in PFI and CBI, whereas other PROMs, such as empowerment and diabetes-related distress, did not sustain their early gains.

This divergence between short-term glycemic effects and long-term complication outcomes is one of the most notable findings of this study and it is not explained by glycemic exposure alone: among participants with baseline HbA1c >7%, HbA1c was lower than in UC at 3–6 months in all three arms (CBI −0.29 and −0.32 points; SI Table SIV), and PTI, which showed the largest early reduction (−0.53 and −0.48), had no signal for complications whereas CBI did. Nor is it explained by sustained PROM benefits, which were also present in arms without a complication signal. These findings suggest that mechanisms beyond sustained glycemic control, and beyond the specific PROMs measured here, may have contributed to the observed long-term differences in complications, but the available data cannot distinguish biological or care-process mechanisms from selection, differential ascertainment, or chance. The separate patient-directed (PTI), professional-directed (PFI), and combined (CBI) arms provide a basis for generating hypotheses about which strategies may be associated with greater long-term benefit, rather than for establishing the underlying mechanism with certainty.

The concept of a legacy effect in diabetes was established by the *Diabetes Control and Complications Trial (*DCCT) [29] and its follow-up, the *Epidemiology of Diabetes Interventions and Complications* (EDIC) study [30], and by the *UK Prospective Diabetes Study (*UKPDS) [31], in which early and intensive glycemic control produced a sustained reduction in complication risk even after the between-group difference in HbA1c narrowed, a phenomenon attributed to “metabolic memory” [32]. The pattern observed in INDICA differs: glycemic separation was small and short-lived, so a metabolic-memory explanation seems less likely, although it cannot be excluded. An alternative is a system- or practice-level legacy effect, in which the intervention changed care processes (screening, treatment decisions, referral) in ways that persisted after 24 months [33], for instance through routines established during the intervention. Transient blood pressure improvements in CBI during the intervention [13] and persistent dietary benefits could lower vascular risk. The latter is consistent with evidence that patient-directed self-management support can yield benefits that outlast the active intervention [33], although, to our knowledge, this has not been shown to translate into fewer complications. Moreover, diet also improved in PTI and PFI, which showed no complication signal, so these changes do not by themselves explain a CBI-specific pattern.

The pattern observed for CBI was directionally consistent across three specifications of the complications outcome (DCSI progression as a count, as a binary threshold, or combined with mortality in a composite outcome), with generally larger estimates among participants with poorer baseline glycemic control. Because these specifications derive from the same DCSI measure, this consistency indicates robustness to modeling choice rather than independent replication. Self-reported hospitalization, a distinct outcome collected by interview rather than from ECR codes, showed a concordant reduction in the CBI arm in both the full sample and the subgroup HbA1c >7% so the overall pattern does not rest on a single data source. PTI was also associated with fewer hospital admissions among participants with baseline HbA1c >7% (p=.049), although this effect was more borderline than that observed for CBI.

These findings are hypothesis-generating. They derive from a subgroup defined after the 24-month results, were not adjusted for multiple comparisons, and rely on routinely coded complications and self-reported hospitalization. We tested multiple related outcomes across two overlapping samples (the full cohort and the subgroup with baseline HbA1c >7%) and four study arms, although the consistency of direction and magnitude across outcomes partially mitigates concern about chance findings, it does not eliminate it, and independent replication would be needed before drawing firmer conclusions. We also considered differential ascertainment of complications between arms. Since the DCSI derives from diagnostic codes entered in routine care. However, we have no indication that complications were recorded less completely in CBI; if anything, the opposite seems more likely, because the decision-support tool embedded in the EHR prompted professionals in PFI and CBI to request diagnostic tests and record diagnoses according to the clinical guideline used in the study. Baseline DCSI (p=.188) and the proportion of patients with DCSI information at five years (95.0–96.8% across arms) were similar between arms, but coding intensity after baseline could not be assessed, and distinguishing true prevention from differences in detection would require process-of-care data (e.g., screening completion and referral timing) that we did not have.

Strengths of this study include the long follow-up of a multicomponent intervention implemented in routine primary care, where long-term follow-up is uncommon [9, 19]; the separate evaluation of patient-directed, professional-directed and combined components; the assessment of clinically meaningful endpoints, including diabetes-related complications and hospitalization, rather than relying exclusively on intermediate biomarkers such as HbA1c; and the combination of ECR-derived and interview-based measures, with laboratory data available for >85% of the cohort.

Several limitations warrant consideration. First, complications were derived from routinely coded EHR data, with inherent variability in coding practices. We excluded 5 of the 32 randomized clusters due to the lack of structured baseline DCSI coding (two in PTI and one in each other arm), and although this reduced noise in the retained sample, the post-randomization exclusion reduced the effective number of clusters and may have affected balance and precision, and some residual under-recording cannot be excluded. Second, self-reported hospitalization and PROM data were available only for the 69.8% of the original cohort who completed the long-term interview, introducing potential attrition and selection and recall bias. The interviews (January 2019-September 2020) also partly coincided with the COVID-19 pandemic. Third, the original trial was powered to detect differences in HbA1c, not long-term outcomes such as mortality, and the low number of deaths precluded a reliable survival analysis. Fourth, no process-of-care data were available to test the proposed system- or practice-level mechanism, such as screening completion rates, referral timing, or treatment thresholds, that would be needed to test this effect directly.

In summary, despite the loss of any measurable effect on HbA1c by 24 months, the CBI intervention was associated, in an exploratory subgroup with baseline HbA1c >7%, with less complication progression, a lower composite of complications or death, and fewer hospitalization at long-term follow-up. Should this pattern be confirmed in future work, it could have implications for the economic evaluation of INDICA, in which CBI was the most costly arm and was dominated on cost-effectiveness grounds at 24 months, driven largely by intervention costs without a corresponding short-term gain in quality-adjusted life-years [15] More broadly, these results underscore the value of long-term, real-world follow-up in evaluating complex interventions for chronic disease. Confirming any specific mechanism, whether related to sustained metabolic effects, cumulative changes in multiple risk factors, or persistence of practice-level changes in care delivery, will require dedicated process-of-care data and independent replication.

## Acknowledgements

We thank all the patients, primary care professionals, and healthcare managers from the Canary Islands Health Service (SCS) who participated in and supported the INDICA study. We are also grateful to Himar González Pacheco for her support with fieldwork tasks, and to Yolanda Marrero and Moisés García Bello for conducting the follow-up telephone interviews with participants.

## Author contributions

PSA and YRF conceptualized and designed the INDICA study with other investigators. YRF was responsible for overall project coordination. MAG-B led the statistical analysis of the long-term follow-up data and contributed to data curation and methodology. YRF, MAG-B, and RML drafted the manuscript. MBC, AMW, PSA and ICG reviewed and edited the manuscript. All authors reviewed, provided critical feedback on, and approved the final version of the manuscript.

## Ethics approval

All participants provided written informed consent at enrolment in the original trial, which included explicit permission to be re-contacted for future follow-up assessments, as well as informed consent for the long-term follow-up evaluation. The original INDICA study protocol was approved by the Scientific and Ethics Committees of both the University Hospital of Canarias (ID: 2012_44) and the University Hospital Nuestra Señora de la Candelaria (ID: EPA-07/10). Additionally, the specific protocol and informed consent procedure for the long-term follow-up study were evaluated and approved by the Clinical Research Ethics Committee (CEIC) of the University Hospital of Canarias (ID: 2015_73; approved on 26 November 2015). The study was conducted in accordance with Good Clinical Practice standards, prevailing local regulatory requirements, and the principles of the Declaration of Helsinki.

## Data availability statement

Data are available on reasonable request. The datasets generated and/or analysed during the current study, including deidentified participant data are available from the corresponding author on reasonable request in the next 10 years.

## Supplementary material

### Supplementary methods

On average, 3.6 HbA1c, 8.0 blood pressure, and 3.2 LDL measurements were obtained per patient. Other biometric parameters were recorded less frequently, averaging 3.8 BMI and 0.4 waist circumference measurements per patient. For the five-year follow-up, the measurements closest to this specific time point were selected. Overall, 1,992 patients (85.3% of the initial cohort) had available measurements both before and after five years, 164 patients (7.3%) had measurements only prior to five years, and 74 patients (3.2%) had measurements only thereafter. Available laboratory and biometric measurements are summarised in Supplementary Table S1. Long-term analyses were not performed for basal glucose, waist circumference, or glomerular filtration rate due to the low number of available measurements for these variables.

**Supplementary Table SI.** Number of patients with follow-up close to 5 years from recruitment, by variable.

| **Measurement** | **Patients with information, n (%)** | **Follow-up since recruitment, years, mean (SD)** | **Included in 5-year analyses** |
|---|---|---|---|
| Total patients in INDICA | 2,334 |  |  |
| **Laboratory and biometric measurements** |  |  |  |
| HbA1c | 2,125 (91.0) | 4.9 (0.5) | Yes |
| Total cholesterol | 2,120 (90.8) | 4.9 (0.5) | Yes |
| Low-density lipoprotein (LDL) | 2,070 (88.7) | 5.0 (0.5) | Yes |
| High-density lipoprotein (HDL) | 2,110 (90.4) | 5.0 (0.5) | Yes |
| Albuminuria/creatinine | 1,662 (71.2) | 4.9 (0.7) | No |
| Basal glucose | 788 (33.8) | 4.8 (0.9) | No |
| Glomerular filtration rate | 214 (9.2) | 4.9 (0.9) | No |
| BMI | 1,570 (67.3) | 4.9 (0.7) | Yes |
| Waist circumference | 567 (24.3) | 4.8 (0.9) | No |
| Systolic Blood Pressure (SBP) | 2,048 (87.7) | 4.9 (0.5) | Yes |
| Diastolic Blood Pressure (DBP) | 2,048 (87.7) | 4.9 (0.5) | Yes |
| **Patient-reported outcome measures** |  |  |  |
| Patients interviewed (PROMs and hospitalizations) | 1,628 (69.8) | 6.2 (0.5) | Yes |
| **Complications and survival** |  |  |  |
| Diabetes complications (DCSI) | 1,951 (83.6) | 5.0 | Yes |
| Survival status information* | 2,233 (95.7) | 6.9 (0.5) | Yes |

Percentages are of the 2,334 patients in the original cohort.
Abbreviations: BMI, body mass index; DBP, diastolic blood pressure; DCSI, Diabetes Complications Severity Index; HDL, high-density lipoprotein; LDL, low-density lipoprotein; SBP, systolic blood pressure.
\*Survival follow-up was censored at 5 years.

**Supplementary Table SII.** Available information at 60 months and time to follow-up, by study arm.

|  | **PTI (n=537)** | **PFI (n=654)** | **CBI (n=557)** | **UC (n=586)** | ***p* value** |
|---|---|---|---|---|---|
| **Laboratory and biometric measurements** |  |  |  |  |  |
| HbA1c available at 60 months, % | 90.7 | 90.2 | 90.7 | 92.7 | 0.455 |
| Total cholesterol available at 60 months, % | 91.1 | 89.6 | 91.0 | 91.8 | 0.590 |
| BMI available at 60 months, % | 67.4 | 70.9 | 67.0 | 63.3 | 0.041 |
| SBP/DBP available at 60 months, % | 86.4 | 89.3 | 85.3 | 89.6 | 0.061 |
| **Patient-reported outcome measures** |  |  |  |  |  |
| Patients interviewed, % | 69.8 | 66.4 | 68.6 | 74.6 | 0.016 |
| Time until interview, years, mean (SD) | 6.6 (0.3) | 6.0 (0.3) | 5.8 (0.3) | 6.5 (0.3) | <0.001 |
| **Long-term complications and survival** |  |  |  |  |  |
| PCHPs included, n/N | 6/8 | 7/8 | 7/8 | 7/8 |  |
| Patients with DCSI information at 5 years, % | 95.9 | 95.0 | 95.2 | 96.8 | 0.990 |
| Patients with survival status information, % | 95.9 | 95.0 | 95.2 | 96.8 | 0.990 |

PTI is an intervention only for patients and family members; PFI is an intervention only for health professionals in primary care; CBI is a combined intervention for patients and professionals; UC is usual care (control).
Abbreviations: BMI, body mass index; CBI, combined intervention; DBP, diastolic blood pressure; DCSI, Diabetes Complications Severity Index; HbA1c, glycated haemoglobin; PCHP, primary care health practice; PFI, professional-targeted intervention; PTI, patient-targeted intervention; SBP, systolic blood pressure; UC, usual care.

**Supplementary Table SIII.** Diabetes complications and scoring of the Diabetes Complications Severity Index (DCSI)

| **Complication** | **ICD code** | **DCSI score** |
|---|---|---|
| **ICD-9 codes** |  |  |
| Retinopathy | 250.5x, 362.01, 362.1, 362.83, 362.53, 362.81, 362.82 | 1 |
|  | 362.02, 361.xx, 369.xx, .00-.99, 379.23 | 2 |
| Nephropathy | 250.4, 580, 581, 581.81, 582, 583, | 1 |
|  | 585, 586, 593.9 | 2 |
| Neuropathy | 356.9, 250.6, 358.1, 951.0, 951.1, 951.3, 354.0-355.9, 713.5, 357.2, 596.54, 337.0, 337.1, 564.5, 563.3, 458.0 | 1 |
| Cerebrovascular | 435 | 1 |
|  | 431, 433, 434, 436 | 2 |
| Cardiovascular | 440.xx, 411, 413, 414, 429.2 | 1 |
|  | 410, 427.1, 427.3, 427.4, 427.5, 412, 428, 440.23, 440.24, 441 | 2 |
| Peripheral vascular disease | 250.7, 442.3, 443.81, 443.9, 892.1, 443.9 | 1 |
|  | 444.22, 785.4, 0.40, 707.1 | 2 |
| Metabolic | 250.1, 250.2, 250.3 | 2 |
| **ICD-10 codes** |  |  |
| Retinopathy | E08.3, E08.31, E08.32, E08.33, E08.36, E08.37, E09.3, E09.31, E09.32, E09.33, E09.36, E09.37, E09.39, E11.3, E11.31, E11.32, E11.33, E11.36, E11.37, E11.39, E13.3, E13.31, E13.32, E13.33, E13.36, E13.37, E13.39, H35.0, H35.00, H35.01, H35.02, H35.03, H35.04, H35.05, H35.06, H35.07, H35.09, H35.35, H35.351, H35.352, H35.353, H35.359, H35.6, H35.60, H35.61, H35.62, H35.63, H35.8, H35.81, H35.82, H35.89, H35.9 | 1 |
|  | E08.34, E08.35, H33, H33.0, H33.1, H33.2, H33.3, H33.4, H33.8, H43.1, H43.10, H43.11, H43.12, H43.13, H54, H54.0, H54.1, H54.2, H54.3, H54.4, H54.5, H54.6, H54.7, H54.8 | 2 |
| Nephropathy | E08.2, E08.21, E08.22, E08.29, E09.2, E09.21, E09.22, E09.29, E11.2, E11.21, E11.22, E11.29, E13.2, E13.21, E13.22, E13.29, N00, N00.0, N00.1, N00.2, N00.3, N00.4, N00.5, N00.6, N00.7, N00.8, N00.9, N03, N03.0, N03.1, N03.2, N03.3, N03.4, N03.5, N03.6, N03.7, N03.8, N03.9, N04, N04.0, N04.1, N04.2, N04.3, N04.4, N04.5, N04.6, N04.7, N04.8, N04.9, N05, N05.0, N05.1, N05.2, N05.3, N05.4, N05.5, N05.6, N05.7, N05.8, N05.9, N18 | 1 |
|  | N19 | 2 |
| Neuropathy | E08.4, E08.40, E08.41, E08.42, E08.43, E08.44, E08.49, E09.4, E09.40, E09.41, E09.42, E09.43, E09.44, E09.49, E11.4, E11.40, E11.41, E11.42, E11.43, E11.44, E11.49, E13.4, E13.40, E13.41, E13.42, E13.43, E13.44, E13.49, G56, G56.0, G56.1, G56.2, G56.3, G56.4, G56.8, G56.9, G57, G57.0, G57.1, G57.2, G57.3, G57.4, G57.5, G57.6, G57.7, G57.8, G57.9, G60.9, G73.3, G90.01, G90.09, G90.8, G90.9, G99.0, H49, H49.0, H49.1, H49.2, H49.3, H49.4, H49.8, H49.9, I95.1, K31.84, K59.1, M14.6, M14.60, M14.61, M14.62, M14.63, M14.64, M14.65, M14.66, M14.67, M14.68, M14.69, N31.9, S04, S04.0, S04.1, S04.2, S04.3, S04.4, S04.5, S04.6, S04.7, S04.8, S04.9 | 1 |
| Cerebrovascular | G45, G45.0, G45.1, G45.2, G45.3, G45.4, G45.8, G45.9 | 1 |
|  | I61, I61.0, I61.1, I61.2, I61.3, I61.4, I61.5, I61.6, I61.8, I61.9, I63, I63.0, I63.1, I63.2, I63.3, I63.4, I63.5, I63.6, I63.8, I63.9, I65, I65.0, I65.1, I65.2, I65.8, I65.9, I66, I66.0, I66.1, I66.2, I66.3, I66.8, I66.9, I67.81 | 2 |
| Cardiovascular | I20, I20.0, I20.1, I20.8, I20.9, I24, I24.0, I24.1, I24.8, I24.9, I25, I25.1, I25.3, I25.4, I25.5, I25.6, I25.7, I25.8, I25.9, I70, I70.0, I70.1, I70.2, I70.3, I70.4, I70.5, I70.6, I70.7, I70.8, I70.9 | 1 |
|  | I21, I21.0, I21.1, I21.2, I21.3, I21.4, I21.9, I22, I22.0, I22.1, I22.2, I22.8, I22.9, I23, I23.0, I23.1, I23.2, I23.3, I23.4, I23.5, I23.6, I23.7, I23.8, I25.2, I46, I46.2, I46.8, I46.9, I47, I47.0, I47.1, I47.2, I47.9, I48, I48.0, I48.1, I48.2, I48.3, I48.4, I48.9, I50, I50.1, I50.2, I50.3, I50.4, I50.8, I50.9, I70.25, I70.26, I71, I71.0, I71.1, I71.2, I71.3, I71.4, I71.5, I71.6, I71.8, I71.9 | 2 |
| Peripheral vascular disease | E08.51, E08.59, E08.621, E09.51, E09.59, E09.621, E11.51, E11.59, E11.621, E13.51, E13.59, E13.621, I70.21, I70.211, I70.212, I70.213, I70.218, I70.219, I72.4, I73.89, I73.9, S91.3, S91.30, S91.31, S91.32, S91.33, S91.34, S91.35 | 1 |
|  | A48.0, E08.52, E09.52, E11.52, E13.52, I74.3, I96, L97, L97.1, L97.2, L97.3, L97.4, L97.5, L97.8, L97.9 | 2 |
| Metabolic | E08.10, E08.649, E09.00, E09.10, E09.649, E11.00, E11.10, E11.649, E13.00, E13.10, E13.649 |  |
|  | E08.01, E08.11, E08.641, E09.01, E09.11, E09.641, E11.01, E11.11, E11.641, E13.01, E13.11, E13.641 |  |

ICD-9, International Classification of Diseases, Ninth Revision; ICD-10, International Classification of Diseases, Tenth Revision. ICD-9 codes were used in primary care and ICD-10 codes in hospital discharge records (CMBD).

**Supplementary Table SIV.** Adjusted mean differences (95% CI) versus usual care in laboratory and biometric measurements over time among participants with baseline HbA1c >7%.

|  | **PTI vs UC (n=261)** |  | **PFI vs UC (n=283)** |  | **CBI vs UC (n=299)** |  |
| **Outcome and time point** | **Adjusted mean difference (95% CI)** | ***p* value** | **Adjusted mean difference (95% CI)** | ***p* value** | **Adjusted mean difference (95% CI)** | ***p* value** |
|---|---|---|---|---|---|---|
| ***HbA1c, %*** |  |  |  |  |  |  |
| 3 months | −0.53 (−0.80 to −0.27) | **<0.001** | −0.29 (−0.55 to −0.02) | **0.033** | −0.29 (−0.55 to −0.03) | **0.029** |
| 6 months | −0.48 (−0.75 to −0.20) | **0.001** | −0.34 (−0.61 to −0.08) | **0.011** | −0.32 (−0.58 to −0.05) | **0.019** |
| 12 months | −0.28 (−0.56 to 0.00) | 0.051 | −0.04 (−0.32 to 0.23) | 0.746 | −0.27 (−0.54 to 0.01) | 0.055 |
| 18 months | −0.07 (−0.37 to 0.23) | 0.642 | −0.24 (−0.52 to 0.03) | 0.086 | −0.25 (−0.53 to 0.03) | 0.085 |
| 24 months | −0.10 (−0.39 to 0.19) | 0.505 | −0.07 (−0.35 to 0.21) | 0.641 | −0.03 (−0.31 to 0.26) | 0.848 |
| 60 months | −0.08 (−0.34 to 0.18) | 0.546 | −0.20 (−0.47 to 0.04) | 0.100 | −0.10 (−0.35 to 0.16) | 0.451 |
| ***BMI, kg/m<sup>2</sup>*** |  |  |  |  |  |  |
| 3 months | −0.23 (−0.66 to 0.20) | 0.300 | −0.02 (−0.42 to 0.37) | 0.911 | 0.00 (−0.40 to 0.39) | 0.984 |
| 6 months | −0.16 (−0.59 to 0.27) | 0.466 | −0.01 (−0.39 to 0.41) | 0.963 | 0.09 (−0.31 to 0.49) | 0.666 |
| 12 months | 0.02 (−0.43 to 0.47) | 0.944 | 0.03 (−0.38 to 0.44) | 0.895 | 0.25 (−0.17 to 0.67) | 0.235 |
| 18 months | −0.40 (−0.86 to 0.06) | 0.092 | −0.43 (−0.85 to 0.00) | 0.051 | −0.07 (−0.50 to 0.37) | 0.770 |
| 24 months | −0.24 (−0.68 to 0.21) | 0.296 | −0.33 (−0.76 to 0.09) | 0.127 | −0.02 (−0.46 to 0.41) | 0.914 |
| 60 months | 0.33 (−0.28 to 0.94) | 0.287 | −0.16 (−0.71 to 0.39) | 0.564 | 0.10 (−0.37 to 0.57) | 0.683 |
| ***SBP, mm Hg*** |  |  |  |  |  |  |
| 3 months | −1.9 (−5.1 to 1.5) | 0.284 | −5.3 (−8.5 to −2.2) | **0.001** | −1.3 (−4.6 to 2.0) | 0.436 |
| 6 months | −0.4 (−3.8 to 2.9) | 0.804 | 2.2 (−3.0 to 3.5) | 0.893 | 1.3 (−1.9 to 4.5) | 0.412 |
| 12 months | −1.7 (−5.0 to 1.6) | 0.321 | −0.9 (−4.1 to 2.3) | 0.585 | −1.6 (−4.9 to 1.7) | 0.349 |
| 18 months | −2.5 (−5.9 to 0.9) | 0.143 | −3.4 (−6.6 to −0.2) | **0.039** | −2.2 (−5.5 to 1.0) | 0.175 |
| 24 months | −3.1 (−6.4 to 0.2) | 0.067 | −1.9 (−5.2 to 1.4) | 0.261 | −5.0 (−8.5 to −1.4) | **0.007** |
| 60 months | 1.0 (−2.2 to 4.2) | 0.547 | −1.3 (−4.4 to 1.9) | 0.433 | 0.3 (−2.8 to 3.4) | 0.858 |
| ***DBP, mm Hg*** |  |  |  |  |  |  |
| 3 months | −1.1 (−3.3 to 1.1) | 0.316 | −2.6 (−4.8 to −0.5) | **0.016** | 0.0 (−2.2 to 2.2) | 0.997 |
| 6 months | −1.5 (−3.7 to 0.7) | 0.192 | −1.3 (−3.4 to 0.9) | 0.250 | −1.8 (−4.0 to 0.3) | 0.099 |
| 12 months | −1.3 (−3.5 to 1.0) | 0.270 | −1.3 (−3.5 to 0.8) | 0.215 | −2.4 (−4.6 to −0.3) | **0.026** |
| 18 months | 0.7 (−1.5 to 3.0) | 0.508 | −0.8 (−3.0 to 1.3) | 0.442 | −0.8 (−2.9 to 1.4) | 0.495 |
| 24 months | −1.4 (−3.6 to 0.7) | 0.198 | −1.8 (−4.0 to 0.3) | 0.096 | −3.8 (−6.1 to −1.6) | **0.001** |
| 60 months | 0.3 (−1.9 to 2.4) | 0.809 | −0.4 (−2.5 to 1.7) | 0.683 | −0.1 (−2.0 to 2.2) | 0.912 |
| ***Total cholesterol, mg/dL*** |  |  |  |  |  |  |
| 6 months | −0.5 (−6.9 to 7.8) | 0.899 | −0.9 (−7.7 to 5.9) | 0.792 | −2.0 (−8.9 to 4.8) | 0.564 |
| 12 months | 5.9 (−1.0 to 12.8) | 0.095 | 3.3 (−3.2 to 9.8) | 0.318 | 3.7 (−2.8 to 10.3) | 0.262 |
| 24 months | 2.5 (−4.6 to 9.6) | 0.491 | −3.3 (−10.4 to 3.9) | 0.373 | −2.3 (−9.0 to 4.3) | 0.492 |
| 60 months | 5.5 (−1.1 to 12.1) | 0.103 | 4.4 (−2.0 to 10.9) | 0.175 | 3.7 (−2.6 to 10.0) | 0.249 |
| ***LDL cholesterol, mg/dL*** |  |  |  |  |  |  |
| 6 months | 4.7 (−1.3 to 10.6) | 0.123 | −3.3 (−8.8 to 2.2) | 0.239 | −1.3 (−6.7 to 4.2) | 0.652 |
| 12 months | 4.7 (−1.0 to 10.4) | 0.108 | 3.0 (−2.4 to 8.4) | 0.272 | 4.0 (−1.4 to 9.5) | 0.148 |
| 24 months | 2.5 (−3.4 to 8.3) | 0.441 | −2.7 (−8.7 to 3.3) | 0.374 | −2.1 (−7.5 to 3.4) | 0.458 |
| 60 months | 1.1 (−4.3 to 6.5) | 0.699 | 3.4 (−1.8 to 8.7) | 0.200 | 1.9 (−3.2 to 7.1) | 0.463 |
| ***HDL cholesterol, mg/dL*** |  |  |  |  |  |  |
| 6 months | 0.5 (−1.4 to 2.4) | 0.578 | 1.6 (−0.3 to 3.4) | 0.095 | 1.4 (−0.4 to 3.2) | 0.140 |
| 12 months | 0.1 (−1.7 to 2.0) | 0.897 | 0.1 (−1.7 to 1.9) | 0.913 | −0.9 (−2.7 to 0.9) | 0.333 |
| 24 months | 0.4 (−1.4 to 2.3) | 0.639 | 1.5 (−0.3 to 3.4) | 0.101 | 0.3 (−1.6 to 2.1) | 0.775 |
| 60 months | 1.7 (−0.1 to 3.4) | 0.067 | 1.0 (−0.8 to 2.7) | 0.281 | 0.4 (−1.3 to 2.1) | 0.646 |

Adjusted mean differences versus usual care, controlled for years since diabetes diagnosis, sex and the baseline value of each variable. n=270 patients in the usual care group.
Abbreviations: BMI, body mass index; CBI, combined intervention; DBP, diastolic blood pressure; HbA1c, glycated haemoglobin; HDL, high-density lipoprotein; LDL, low-density lipoprotein; PFI, professional-targeted intervention; PTI, patient-targeted intervention; SBP, systolic blood pressure; UC, usual care.

**Supplementary Table SV.** Patient-reported outcomes over time among participants with baseline HbA1c >7%: adjusted mean differences (95% CI) versus usual care.

|  | **PTI vs UC (n=261)** |  | **PFI vs UC (n=283)** |  | **CBI vs UC (n=299)** |  |
| **Outcome and time point** | **Adjusted mean difference (95% CI)** | ***p* value** | **Adjusted mean difference (95% CI)** | ***p* value** | **Adjusted mean difference (95% CI)** | ***p* value** |
|---|---|---|---|---|---|---|
| **Cognitive-attitudinal outcomes** |  |  |  |  |  |  |
| ***Knowledge (DIATEK)*** |  |  |  |  |  |  |
| 12 months | 0.6 (−0.1 to 1.2) | 0.114 | −0.6 (−1.3 to 0.04) | 0.068 | 0.5 (−0.1 to 1.2) | 0.126 |
| 24 months | 0.6 (−0.01 to 1.3) | 0.054 | −0.6 (−1.3 to −0.1) | 0.075 | 0.3 (−0.3 to 1.0) | 0.342 |
| 60 months | 1.4 (0.6 to 2.2) | **<0.001** | 0.3 (−0.5 to 1.1) | 0.447 | 0.4 (−0.4 to 1.1) | 0.350 |
| ***Empowerment (DES-SF)*** |  |  |  |  |  |  |
| 12 months | 1.4 (−1.6 to 4.3) | 0.365 | 4.7 (2.4 to 7.1) | **<0.001** | 4.5 (2.0 to 6.9) | **<0.001** |
| 24 months | 2.5 (0.7 to 4.4) | 0.007 | 1.9 (0.4 to 3.7) | **0.045** | 2.7 (0.9 to 4.6) | **0.003** |
| 60 months | 0.9 (−0.9 to 2.7) | 0.312 | 0.2 (−1.6 to 2.0) | 0.839 | 0.0 (−1.8 to 1.8) | 0.992 |
| **Behavioural outcomes** |  |  |  |  |  |  |
| ***Adherence to Mediterranean diet (MEDAS)*** |  |  |  |  |  |  |
| 6 months | 0.0 (−0.5 to 0.5) | 0.986 | −0.8 (−1.3 to −0.3) | <0.001 | 0.4 (−0.1 to 0.9) | 0.107 |
| 12 months | 0.5 (−0.1 to 1.2) | 0.127 | −1.3 (−1.9 to −0.7) | <0.001 | 0.1 (−0.6 to 0.7) | 0.871 |
| 18 months | 0.7 (0.2 to 1.3) | **0.009** | 0.0 (−0.5 to 0.5) | 0.984 | 0.9 (0.4 to 1.4) | **0.001** |
| 24 months | 0.6 (0.1 to 1.1) | **0.033** | −0.2 (−0.7 to 0.4) | 0.499 | 0.6 (0.1 to 1.1) | **0.020** |
| 60 months | 0.4 (−0.1 to 1.0) | 0.114 | 0.4 (−0.1 to 1.0) | 0.124 | 0.5 (0.1 to 1.1) | **0.045** |
| ***Diabetes distress (DDS2)*** |  |  |  |  |  |  |
| 12 months | −0.20 (−0.53 to 0.13) | 0.241 | −0.24 (−0.56 to 0.07) | 0.127 | −0.35 (−0.66 to −0.05) | **0.023** |
| 24 months | −0.33 (−0.61 to −0.06) | **0.017** | −0.23 (−0.51 to 0.05) | 0.104 | −0.18 (−0.46 to 0.09) | 0.199 |
| 60 months | −0.06 (−0.33 to 0.21) | 0.669 | −0.04 (−0.31 to 0.23) | 0.785 | 0.03 (−0.24 to 0.29) | 0.847 |
| **Health-related quality of life and symptoms** |  |  |  |  |  |  |
| ***Diabetes-dependent quality of life (ADDQoL)*** |  |  |  |  |  |  |
| 6 months | 0.24 (−0.10 to 0.58) | 0.168 | −0.11 (−0.45 to 0.22) | 0.510 | 0.06 (−0.27 to 0.39) | 0.739 |
| 12 months | 0.42 (−0.01 to 0.84) | **0.046** | 0.38 (−0.01 to 0.76) | 0.056 | 0.81 (0.43 to 1.20) | **<0.001** |
| 18 months | 0.33 (−0.01 to 0.67) | 0.058 | −0.14 (−0.48 to 0.21) | 0.435 | 0.19 (−0.14 to 0.52) | 0.260 |
| 24 months | 0.18 (−0.15 to 0.51) | 0.285 | −0.09 (−0.43 to 0.25) | 0.605 | −0.04 (−0.38 to 0.30) | 0.819 |
| 60 months | 0.06 (−0.27 to 0.40) | 0.705 | −0.04 (−0.38 to 0.29) | 0.806 | −0.07 (−0.40 to 0.26) | 0.682 |
| ***Health-related quality of life (EQ-5D-5L index)*** |  |  |  |  |  |  |
| 6 months | 0.03 (−0.03 to 0.09) | 0.386 | 0.02 (−0.05 to 0.08) | 0.610 | −0.02 (−0.08 to 0.04) | 0.500 |
| 12 months | −0.01 (−0.08 to 0.05) | 0.654 | −0.02 (−0.08 to 0.05) | 0.612 | −0.03 (−0.10 to 0.03) | 0.276 |
| 18 months | 0.02 (−0.04 to 0.08) | 0.536 | 0.01 (−0.06 to 0.07) | 0.847 | −0.03 (−0.10 to 0.03) | 0.287 |
| 24 months | 0.02 (−0.05 to 0.08) | 0.627 | 0.00 (−0.06 to 0.06) | 0.966 | −0.04 (−0.10 to 0.03) | 0.259 |
| 60 months | 0.02 (−0.04 to 0.09) | 0.473 | 0.02 (−0.04 to 0.08) | 0.617 | 0.03 (−0.03 to 0.09) | 0.383 |
| ***Self-perceived health (EQ-5D VAS)*** |  |  |  |  |  |  |
| 6 months | 1.8 (−2.3 to 5.9) | 0.380 | −0.6 (−4.5 to 3.4) | 0.779 | 2.8 (−1.2 to 6.8) | 0.170 |
| 12 months | 1.1 (−3.1 to 5.3) | 0.610 | 0.5 (−3.5 to 4.5) | 0.819 | 1.2 (−2.9 to 5.3) | 0.565 |
| 18 months | 0.1 (−4.2 to 4.4) | 0.948 | 0.9 (−3.1 to 4.9) | 0.655 | 0.7 (−3.4 to 4.9) | 0.726 |
| 24 months | 1.5 (−2.7 to 5.6) | 0.488 | 0.7 (−3.4 to 4.7) | 0.749 | 1.6 (−2.4 to 5.7) | 0.431 |
| 60 months | 4.4 (0.7 to 8.2) | **0.020** | 5.9 (2.1 to 9.6) | **0.002** | 3.8 (0.1 to 7.5) | **0.044** |

Adjusted mean differences versus usual care, controlled for years since diabetes diagnosis, sex and the baseline value of each variable (n=270 in the usual care group). For smoking status, logistic regression was performed only in ever-smokers, controlled for years since diabetes diagnosis and patient sex.
Abbreviations: ADDQoL, Audit of Diabetes-Dependent Quality of Life; CBI, combined intervention; DDS2, Diabetes Distress Scale (2-item); DES-SF, Diabetes Empowerment Scale-Short Form; DIATEK, Diabetes Knowledge Test; EQ-5D-5L, EuroQol 5-dimension 5-level questionnaire; HbA1c, glycated haemoglobin; MEDAS, Mediterranean Diet Adherence Screener; PFI, professional-targeted intervention; PTI, patient-targeted intervention; UC, usual care; VAS, visual analogue scale.

